# Beyond the Lesion: Adaptive Spatial Routing Reveals Modality- and Task-Dependent Representation Strategies in Medical Image Classification

**DOI:** 10.64898/2026.11.30.26369298

**Authors:** Sarthak Mahapatra, Mauro Nievas Offidani, Mihir Gupta

## Abstract

Segmentation-guided classification commonly uses a predefined spatial representation, although lesion, perilesional, and global information may contribute differently to distinct diagnostic tasks. We investigated spatial representation across breast ultrasound benign–malignant classification, chest radiograph tuberculosis detection, dermoscopic benign–malignant classification, and three-class brain magnetic resonance imaging (MRI) tumor classification. First, we compared full images, soft and hard masking, tight lesion crops, and lesion crops with 25% padding. Second, we examined classification robustness under controlled segmentation-mask perturbations. Third, we introduced the Adaptive Spatial Routing Mixture-of-Experts (ASR-MoE), a representation-aware classifier with separately encoded region of interest (ROI), lesion-removed context, and full-image views and case-specific routing. In the fixed-representation study, the padded ROI showed chance-corrected area under the receiver operating characteristic curve (AUC) retention of 57.8%, 90.8%, 89.8%, and 37.0% across the four tasks, respectively. Perturbation effects varied with error type and masking strategy, and geometric overlap did not consistently predict downstream performance. ASR-MoE produced mean AUCs of 0.861 *±* 0.022, 0.821 *±* 0.033, 0.729 *±* 0.016, and 0.973 *±* 0.004, respectively, while exposing different learned routing mixtures across tasks and individual images. Computational profiling showed that ASR-MoE used 16.90 million total parameters compared with 21.67 million for the baseline models and exhibited lower observed graphics processing unit (GPU) memory usage, utilization, and mean power draw, but higher inference latency and lower throughput. The principal contribution is an empirical account of task-specific spatial signal retention and robustness together with a classifier that makes relative representation reliance observable.

## 1 Introduction

Deep learning has become central to medical image analysis, with segmentation providing anatomically defined regions for subsequent image interpretation [1–4]. Encoder–decoder methods such as U-Net and its variants have advanced lesion and organ delineation, while attention mechanisms and transformer-based segmentation extend spatial feature modeling [5, 6]. Beyond producing boundaries, segmentation can supply region-of-interest (ROI) crops, masked inputs, or spatial constraints for downstream classification [7–9]. Such segmentation-guided pipelines can suppress irrelevant background, focus feature extraction on a clinically defined structure, or preserve anatomical context around it.

We refer to the spatial representation as the particular view of the input supplied to the classifier: either the original image, a mask-weighted image, a hard-isolated region, or a lesion-centered crop with or without surrounding tissue. In segmentation-guided pipelines using a prespecified crop or masking rule, this choice is fixed during model design [7, 8]. However, both imaging modality and diagnostic task can alter the value of information inside and outside the target structure. In dermoscopy, lesion appearance and the surrounding skin can influence diagnostic discrimination [8, 10]; in breast ultrasound, localization and perilesional characteristics inform lesion-centered analysis [11–13]. In chest radiography, lung localization has been used to support tuberculosis screening without necessarily reducing the task to a small focal crop [14, 15]. In contrast-enhanced brain MRI, the tumor’s relationship to neighboring anatomy may help distinguish tumor classes [16]. These examples illustrate why a universal preprocessing choice is suboptimal.

It is also unclear whether geometric segmentation accuracy is sufficient to predict classification robustness. Mahbod et al. [8] reported that background removal and dilated cropping can alter classification performance, and work on highly multiplexed tissue imaging has shown that segmentation errors propagate to downstream analysis [17]. However, standard segmentation metrics may not capture these effects. Dice overlap measures geometric agreement between masks [18] but does not directly quantify whether the image evidence used by a downstream classifier is preserved. As a result, two perturbed masks can have similar Dice overlap with a reference segmentation yet retain different image content. For example, a mask that misses the lesion center may discard informative internal texture, whereas one that preserves only a narrow boundary may retain informative edges despite low overall overlap. This motivates studying perturbation geometry and whether attenuating the background is more tolerant of localization errors than eliminating it completely.

In this study, we addressed three connected questions: (i) how much classification signal is retained by alternative fixed spatial representations; (ii) how controlled mask errors and the masking type affect that signal; and (iii) whether a classifier can learn case-specific reliance on lesion, context, and global views. For the third question, we introduce the Adaptive Spatial Routing Mixture-of-Experts (ASR-MoE), a novel representation-aware segmentation-guided classifier. Its design builds on the general principle of learned expert combination [19, 20], but applies it to three explicitly defined spatial views. We hypothesized that spatial reliance and robustness would vary across the studied modality–task combinations.

## 2 Materials and Methods

### 2.1 Study Design

We conducted a retrospective computational analysis with three connected stages: fixed spatial signal-retention comparisons (Fig. 1), segmentation-perturbation robustness testing (Fig. 2), and case-specific adaptive spatial routing using the ASR-MoE architecture (Fig. 3).

**Fig. 1.**
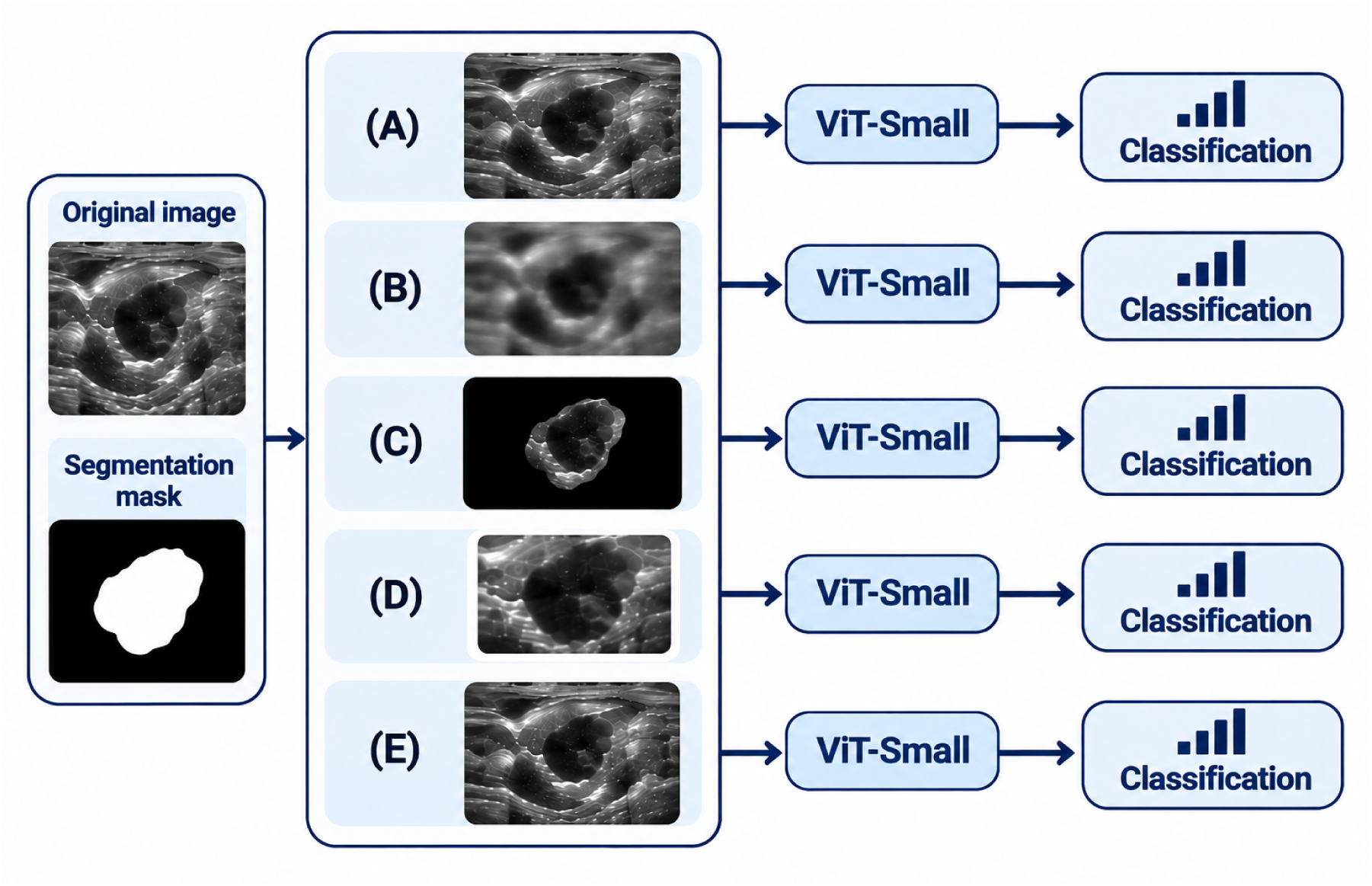
Schematic overview of the fixed spatial representation experiment. (A) Full image, (B) soft mask, (C) hard mask, (D) tight lesion crop, and (E) ROI crop with 25% padding are independently evaluated for downstream classification

**Fig. 2.**
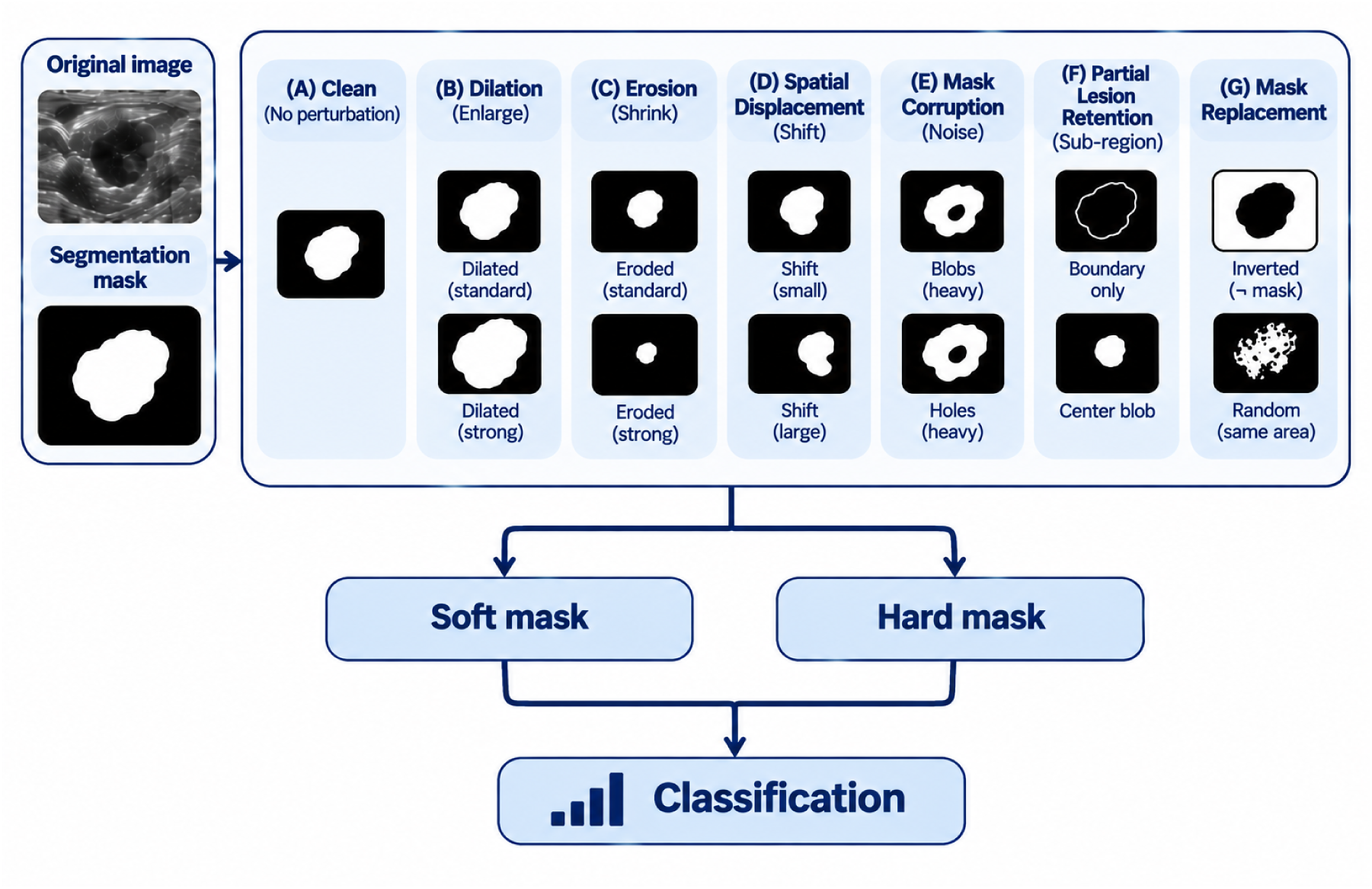
Segmentation-mask perturbation and classification workflow. The evaluated conditions include (A) clean mask, (B) dilation, (C) erosion, (D) spatial displacement, (E) mask corruption, (F) partial lesion retention, and (G) mask replacement. Perturbed masks are applied using soft- and hard-masking strategies. Downstream classification performance and Dice similarity are evaluated relative to the corresponding clean-mask conditions

**Fig. 3.**
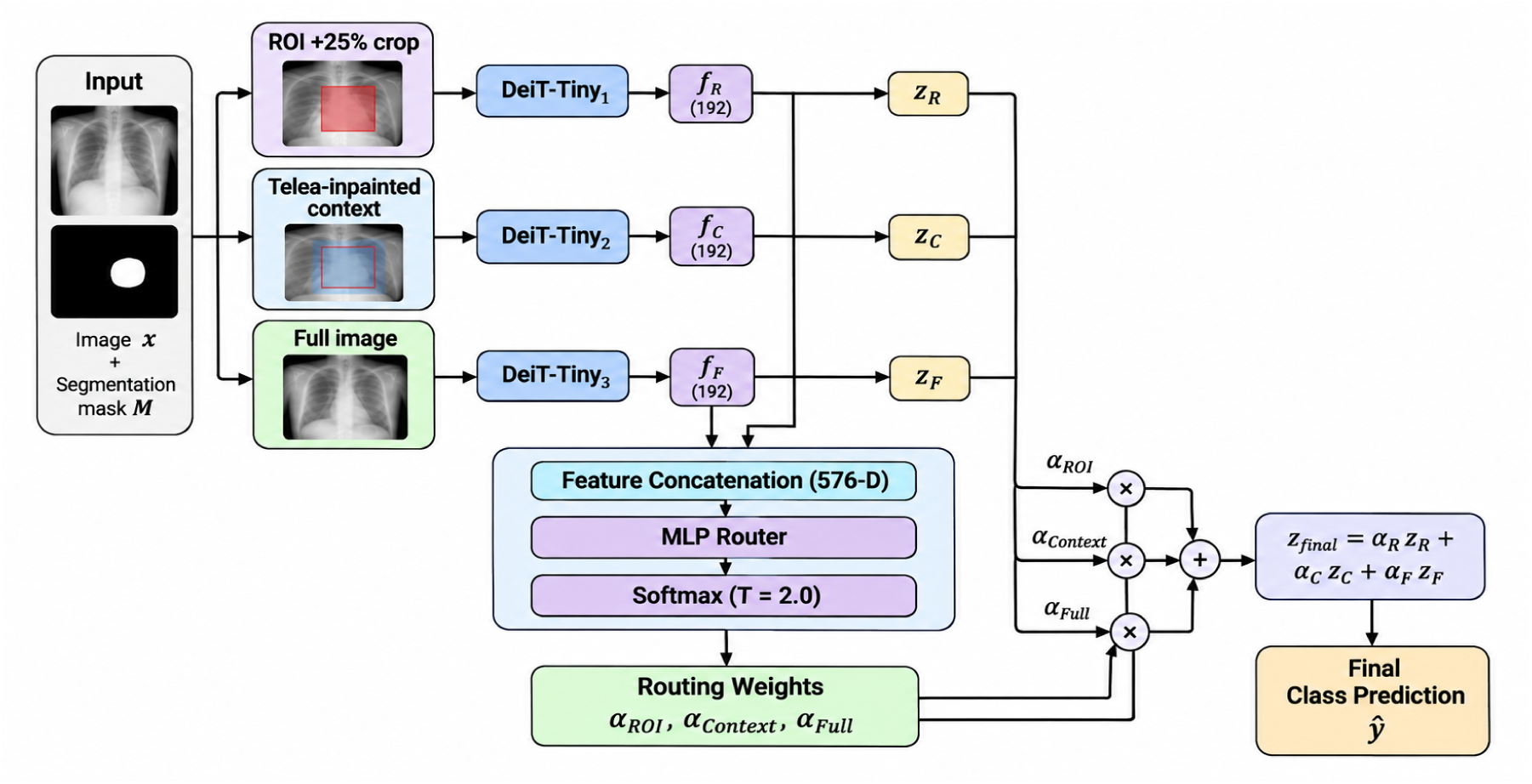
ASR-MoE architecture. Three complementary spatial representations (ROI, lesion-removed context, and full image) are independently encoded and adaptively combined through a learned routing mechanism to produce a case-specific classification prediction

Fig. 1 provides an overview of the fixed-representation and Fig. 2 shows an overview of the segmentation-perturbation experiments, while Fig. 3 illustrates the ASR-MoE architecture.

### 2.2 Datasets and Classification Tasks

All our experiments used publicly available two-dimensional medical images with classification labels and corresponding segmentation information. The same training/validation/test split was maintained across model seeds. Splits were performed at the patient level to avoid sharing images from the same patient across partitions; where multiple images or slices represented a patient, group membership was respected. The dataset-specific cohort sizes and tasks are summarized in Table 1. For the normal-versus-tuberculosis task in chest radiography, we used the public chest radiograph resource described by Jaeger et al. [21]. That resource was assembled from posteroanterior radiographs originating in Montgomery County, Maryland, USA, and Shenzhen No. 3 People’s Hospital, China, and released for computer-aided tuberculosis screening with radiologist annotations. The cited original publication documents the underlying radiograph resource. For benign-versus-malignant breast ultrasound classification, we used BUS-BRA [22], a curated breast ultrasound resource published for evaluation of computer-aided diagnosis systems with lesion annotations. The original dataset and annotations are described in the cited publication and associated public release [23].

**Table 1.** Dataset characteristics and classification tasks. Total and held-out test image counts correspond to the analyzed cohorts used in this study.

| Dataset | Modality | Classification task | Total images | Test images |
|---|---|---|---|---|
| BUS-BRA | Breast ultrasound | Benign vs. malignant | 1,875 | 375 |
| Chest radiography | Chest radiography | Normal vs. tuberculosis | 560 | 112 |
| ISIC 2018 | Dermoscopy | Benign vs. malignant | 3,669 | 734 |
| Brain MRI | Contrast-enhanced T1 MRI | 3-class tumor classification | 3,064 | 613 |

For benign-versus-malignant dermoscopy classification, we analyzed 3,669 images associated with the ISIC 2018 Task 1 lesion-segmentation resources [10, 24]. The ISIC challenge aggregates publicly released lesion images and annotations; the associated HAM10000 collection includes images acquired over approximately two decades through the Medical University of Vienna, Austria, and a skin cancer practice in Queensland, Australia.

For three-class brain MRI tumor classification, we used the contrast-enhanced T1-weighted collection of Cheng et al. [16], publicly distributed through Figshare [25]. The dataset contains two-dimensional images from 233 patients labeled glioma, meningioma, or pituitary tumor, with provided tumor-region annotations. Patient grouping was preserved in splitting to avoid cross-partition leakage.

### 2.3 Model Training and Evaluation

#### 2.3.1 Experiment 1: fixed spatial representations

We evaluated five views derived from the original image and its corresponding segmentation mask: (1) the full image; (2) a soft-masked image emphasizing the ROI while attenuating, but retaining, outside-ROI information; (3) a hard-masked image setting pixels outside the segmented ROI to background while retaining the lesion’s position within the original image frame; (4) a tight lesion crop defined by the segmentation bounding box; and (5) an ROI crop with 25% padding around that bounding box. Unlike a tight crop, the padded crop retains a surrounding margin that may contain perilesional tissue and anatomical relationships. This choice was motivated by studies showing that tumor-adjacent information can aid brain MRI tumor classification and breast ultrasound nodule assessment [12, 16]. The 25% margin was a prespecified experimental choice, not a literature-established optimum.

A ViT-Small classifier (vit_small_patch16_224) [26] was trained on full images and evaluated on all five representations. The primary metric was AUC; retention relative to the full-image condition was defined as

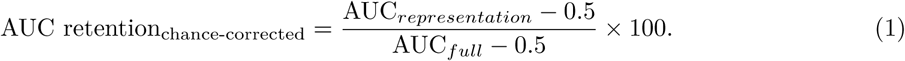

This is a signal-retention analysis, not a context-only ablation or a causal attribution of image regions. Figs. 1 and 2 summarize the fixed-view and perturbation designs.

#### 2.3.2 Experiment 2: segmentation-mask perturbation robustness

Experiment 2 evaluated how segmentation quality and mask incorporation affected downstream classification. The classifier was trained using clean soft-masked images and then evaluated after controlled perturbations of the segmentation mask under both soft- and hard-masking strategies. Perturbations included erosion, dilation, small and large spatial shifts, strong erosion and dilation, boundary-only masks, synthetic holes and blobs, center blobs, random masks, and mask inversion. Performance was expressed as change in AUC relative to the corresponding clean-mask condition. Dice similarity between the clean and perturbed masks was used to test whether geometric overlap predicted downstream AUC degradation.

Each perturbed segmentation mask was combined with its corresponding original input image to construct the test representation; the mask alone was not a classifier input.

#### 2.3.3 Experiment 3: Adaptive Spatial Routing Mixture-of-Experts

ASR-MoE tested whether a classifier could learn case-specific weighting of distinct spatial views instead of receiving a single fixed representation. Three complementary views were constructed from each image. The *ROI view* was a segmentation-bounding-box crop with 25% padding in both spatial dimensions and resized to 224 × 224 pixels. The *context view* was generated by removing the segmented lesion from the full image using Telea inpainting [27], thereby preserving surrounding anatomy while suppressing the lesion itself. The *full-image view* preserved the original image.

Three independent pretrained DeiT-Tiny (deit_tiny_patch16_224) encoders [28] processed the ROI, context, and full-image views. Each encoder produced a compact 192-dimensional feature vector followed by an expert-specific classification head. Using compact DeiT-Tiny experts supports a parameter-efficient three-view design: their 192-dimensional features yield a 576-dimensional concatenated router input, compared with 1,152 dimensions for three 384-dimensional encoders. The measured parameter count and runtime of the evaluated implementation are reported in Results. Encoder parameters were frozen except for the final three transformer blocks. The three feature vectors were concatenated and passed to a multilayer perceptron router. Router logits were initialized to zero, producing uniform initial routing, and converted to normalized routing weights using a softmax temperature of 2.0:

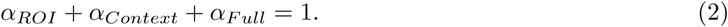

The final prediction was the weighted sum of expert logits:

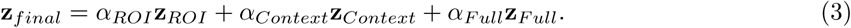

Training included the final ASR-MoE classification loss and auxiliary losses for each expert, with auxiliary weight *λ_aux_* = 0.3. Gradient norm was clipped at 1.0. The architecture is shown in Fig. 3. We hypothesized that no single spatial representation would be optimal across modality–task combinations or individual cases. ASR-MoE was therefore designed to learn, for each case, how to distribute reliance among lesion-centered, surrounding-context, and full-image views. We also assessed whether lesion extent and boundary complexity were associated with this learned routing.

Images were resized to 224 × 224 pixels and normalized with ImageNet mean and standard deviation. Fixed, stratified 64%/16%/20% training/validation/test partitions were established using patient-level grouping and were maintained across the four training seeds (42, 123, 2026, and 3407; split seed 2026). Experiments used inverse-frequency class-weighted cross-entropy to address underrepresented classes. Models were optimized with AdamW [29] (learning rate 1 × 10^−4^; batch size 16), up to 50 epochs and early-stopping patience of five epochs. Experiment 1 selected the minimum-validation-loss checkpoint; ASR-MoE selected the maximum-validation-AUC checkpoint. Experiments were conducted using a Kaggle NVIDIA Tesla T4 environment, Python 3.12.12, PyTorch 2.9.0 [30], and CUDA 12.6 [31].

AUC was the primary discrimination metric, with accuracy also reported. For the three-class brain MRI tumor-classification task, AUC was macro-averaged one-vs-rest AUC. Summary values are mean ± standard deviation over four independently trained models.

### 2.4 Outcomes and Statistical Analysis

For Experiment 1, predictions were averaged across the four seeds after aggregation by unique test identifier. We used 5,000 stratified paired bootstrap resamples of those identifiers to estimate ensemble AUC, paired ΔAUC relative to the full-image condition, and 95% confidence intervals. These intervals characterize resampling uncertainty and should not be confused with across-seed standard deviations. For the duplicate-safe ensemble comparisons of ROI +25% against full images and tight crops, correlated ROC AUCs in the three binary classification tasks were assessed using paired DeLong tests [32]. The multiclass brain MRI comparisons used paired permutation tests (10,000 permutations). Benjamini–Hochberg false-discovery-rate correction was applied across these eight comparisons [33]. These tests use duplicate-safe ensemble predictions and are reported separately from the four-seed mean AUCs. For Experiment 2, Spearman correlation quantified the relationship between Dice similarity of perturbed versus original masks and AUC change.

For ASR-MoE, routing weights were summarized across training seeds. For case-level analyses, weights associated with the same held-out image were averaged across seeds before visualization or morphology testing. Because a model’s relative use of lesion and context might depend on how much of the field of view a lesion occupies and on the irregularity of its boundary, we tested two prespecified morphological correlates. Lesion extent was mask area divided by total image area; boundary complexity was normalized perimeter *P*/√*A*, reducing the direct dependence of raw perimeter on lesion size. Spearman correlations between each morphology descriptor and ROI, context, and full-image routing weights were corrected with the Benjamini–Hochberg false-discovery-rate procedure [33].

## 3 Results

### 3.1 Experiment 1 – Spatial Representations

The amount of discriminative information retained after spatial restriction varied substantially across imaging tasks (Table 2; Fig. 4). Full images produced the highest mean AUC in all four datasets, but the magnitude of performance retained by restricted representations differed markedly by task.

**Fig. 4.**
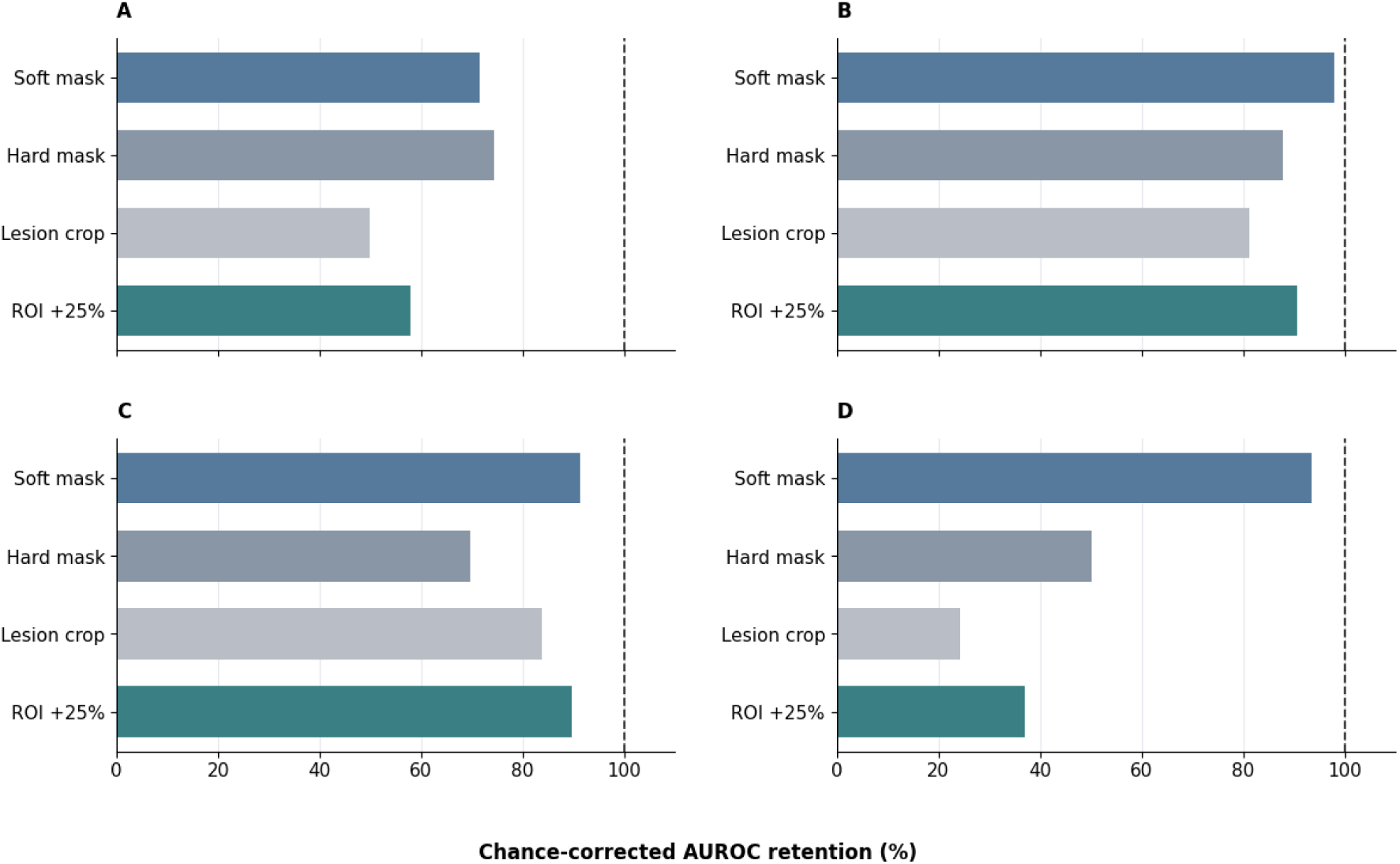
Chance-corrected AUROC retention across spatial representations. Comparison of soft masking, hard masking, tight lesion cropping, and ROI cropping with 25% padding across (A) breast ultrasound, (B) chest radiography, (C) dermoscopy, and (D) brain MRI. Retention was calculated relative to the full-image AUROC using the chance-corrected ratio of the four-seed mean AUROCs. The dashed vertical line at 100% represents full-image performance. Values below 100% indicate reduced discrimination relative to the full image, whereas values above 100% indicate higher discrimination spatial shift reduced AUC by 0.082 and 0.268, respectively. Random masks produced the same directional pattern in chest radiography (ΔAUC −0.082 soft vs. −0.267 hard) and BUS-BRA (−0.184 vs. −0.368). The advantage was not universal, demonstrating that robustness cannot be summarized by masking strategy alone.

**Table 2.** Experiment 1: AUC across five fixed spatial representations. AUC is reported as mean ± SD across four independent training runs, alongside chance-corrected AUC retention and ensemble-based paired ΔAUC relative to the full-image condition with 95% confidence intervals.

| Dataset | Representation | AUC (mean ± SD) | Chance-corrected retention (%) | ΔAUC vs. Full (95% CI) |
|---|---|---|---|---|
| BUS-BRA | Full image | 0.915 ± 0.018 | 100.0 | Reference |
|  | Soft mask | 0.796 ± 0.032 | 71.3 | −0.127 [−0.170, −0.086] |
|  | Hard mask | 0.808 ± 0.080 | 74.2 | −0.086 [−0.131, −0.045] |
|  | Lesion crop | 0.707 ± 0.054 | 49.9 | −0.227 [−0.292, −0.165] |
|  | ROI +25% | 0.740 ± 0.057 | 57.8 | −0.179 [−0.237, −0.123] |
| Chest radiography | Full image | 0.869 ± 0.014 | 100.0 | Reference |
|  | Soft mask | 0.862 ± 0.014 | 98.1 | −0.007 [−0.038, 0.024] |
|  | Hard mask | 0.824 ± 0.022 | 87.8 | −0.027 [−0.087, 0.033] |
|  | Lesion crop | 0.800 ± 0.023 | 81.3 | −0.043 [−0.109, 0.021] |
|  | ROI +25% | 0.835 ± 0.043 | 90.8 | −0.026 [−0.081, 0.024] |
| ISIC | Full image | 0.813 ± 0.005 | 100.0 | Reference |
|  | Soft mask | 0.786 ± 0.013 | 91.4 | −0.037 [−0.067, −0.006] |
|  | Hard mask | 0.718 ± 0.037 | 69.6 | −0.093 [−0.134, −0.052] |
|  | Lesion crop | 0.763 ± 0.017 | 84.0 | −0.051 [−0.087, −0.014] |
|  | ROI +25% | 0.781 ± 0.018 | 89.8 | −0.017 [−0.044, 0.010] |
| Brain MRI | Full image | 0.995 ± 0.003 | 100.0 | Reference |
|  | Soft mask | 0.962 ± 0.020 | 93.3 | −0.025 [−0.040, −0.012] |
|  | Hard mask | 0.748 ± 0.042 | 50.1 | −0.210 [−0.258, −0.167] |
|  | Lesion crop | 0.620 ± 0.038 | 24.2 | −0.351 [−0.399, −0.303] |
|  | ROI +25% | 0.683 ± 0.052 | 37.0 | −0.263 [−0.297, −0.230] |

Across the four classification tasks, the chance-corrected retention estimates provide a common reference to the full-image discrimination above the 0.5 chance level. Chest radiography retained comparatively strong discrimination under soft masking and ROI padding, whereas the effects of restricting spatial information were more pronounced for brain MRI. BUS-BRA and ISIC showed intermediate, representation-dependent patterns. These differences are consistent with the task-specific paired AUC comparisons and motivate evaluating spatial representations rather than assuming that a single masking or cropping strategy is optimal. Online Resource 1, Table S1 reports the corresponding classification accuracies.

Additional paired comparisons based on duplicate-safe ensemble predictions are reported in Online Resource 1, Table S2. DeLong tests were used for the three binary classification tasks, and paired permutation tests were used for multiclass brain MRI. After Benjamini–Hochberg correction across eight comparisons, ROI +25% differed from full-image classification in BUS-BRA and brain MRI and from tight cropping in brain MRI. The ROI +25% improvements over tight cropping in BUS-BRA and ISIC were nominally significant but did not survive false-discovery-rate correction.

### 3.2 Experiment 2 – Segmentation Robustness

Segmentation-mask perturbations produced heterogeneous effects on downstream AUC (Fig. 5). Small shifts and limited erosion or dilation were generally well tolerated, whereas structurally disruptive perturbations produced larger losses. Importantly, the effect depended on both the perturbation and the way the mask was incorporated into the classifier.

**Fig. 5.**
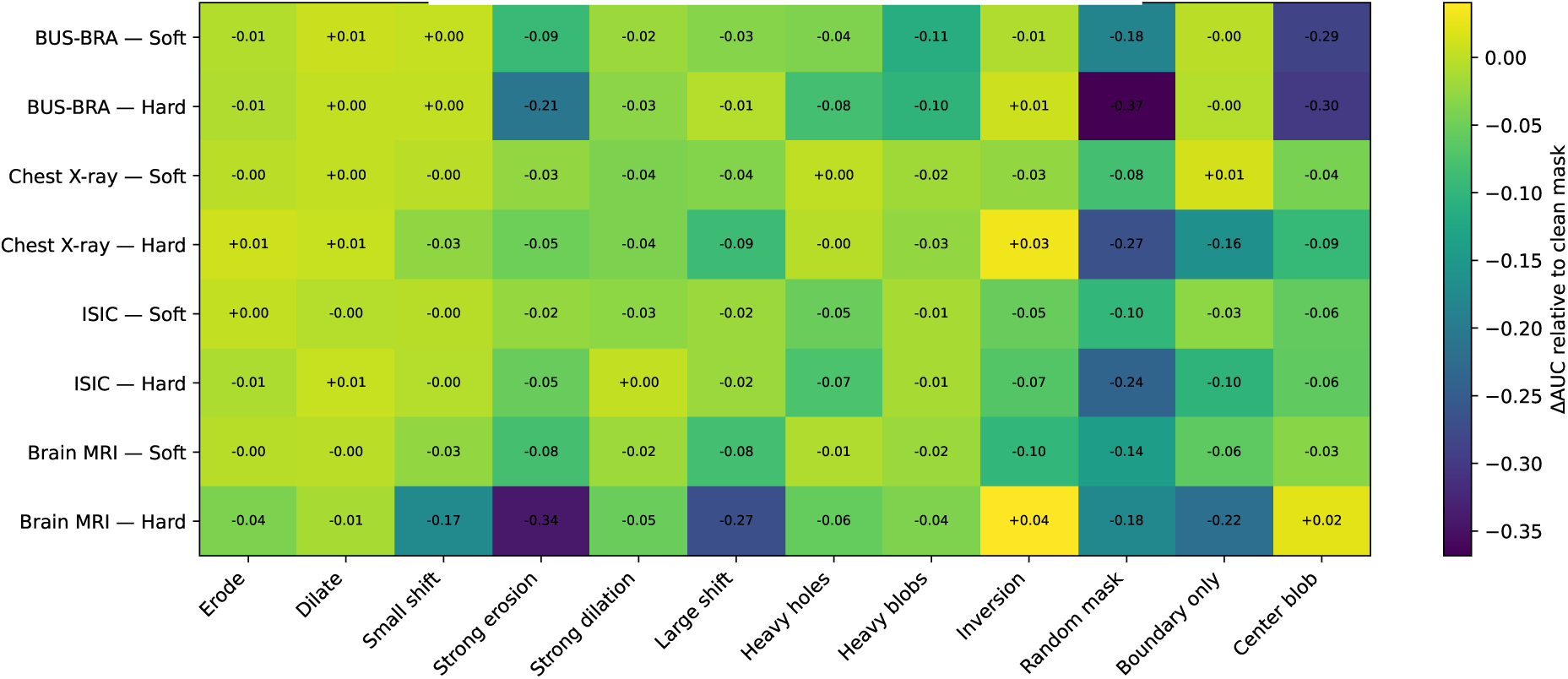
Classification sensitivity to segmentation-mask perturbations. Heatmap values show ΔAUC relative to the clean-mask baseline for each masking strategy. Negative values indicate loss of discrimination after perturbation. The pattern demonstrates that robustness depends on perturbation type, modality, and whether information outside the ROI is attenuated or removed

Soft masking frequently buffered severe perturbations relative to hard masking. In brain MRI, strong erosion reduced AUC by 0.081 under soft masking compared with 0.340 under hard masking; a large

Geometric mask overlap also did not consistently predict downstream classification utility (Fig. 6). Dice–ΔAUC correlation was significant for ISIC under soft masking (*ρ* = 0.622, *p* = 0.031) and hard masking (*ρ* = 0.678, *p* = 0.015), and was particularly strong for brain MRI under soft masking (*ρ* = 0.930, *p <* 0.001). In contrast, associations were not significant for BUS-BRA, chest radiography, or brain MRI under hard masking. A particularly illustrative BUS-BRA hard-mask comparison was the boundary-only perturbation: despite a Dice of only 0.081, AUC remained close to the clean baseline (ΔAUC −0.004), whereas a center-blob perturbation with a higher Dice of 0.280 produced a much larger AUC reduction (ΔAUC −0.299). These results show that downstream robustness is determined not only by geometric segmentation accuracy but also by the type of segmentation error and how the mask is incorporated into the classifier. Online Resource 1, Table S3 gives the full perturbation-by-masking results and Online Resource 1, Table S4 reports the task-specific Dice–AUC correlations; these detailed results support the conclusion that the relationship is not universal. Together, Experiments 1 and 2 showed that both spatial representation and tolerance to imperfect localization are task-dependent.

**Fig. 6.**
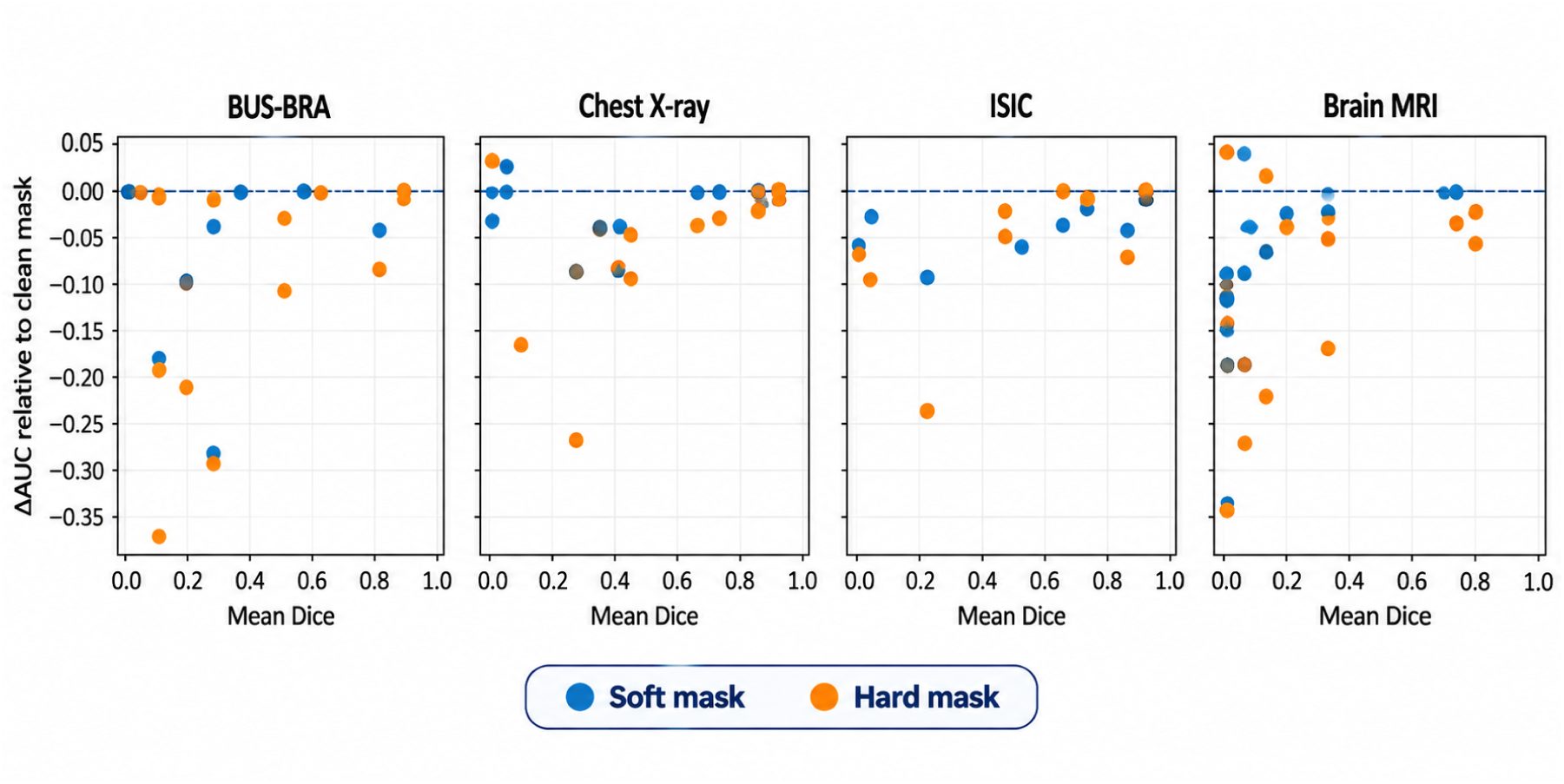
Relationship between segmentation fidelity and downstream classification. Each panel relates mean Dice similarity of the perturbed mask to ΔAUC relative to the corresponding clean-mask baseline. Blue and orange markers represent soft and hard masking, respectively. The dashed horizontal line indicates no change in AUC

### 3.3 Experiment 3 – ASR-MoE

#### 3.3.1 Classification Performance

ASR-MoE performance and mean routing weights are summarized in Table 3 and Fig. 7. Brain MRI achieved the highest mean AUC (0.973 *±* 0.004), followed by BUS-BRA (0.861 *±* 0.022), chest radiography (0.821 *±* 0.033), and ISIC (0.729 *±* 0.016).

**Fig. 7.**
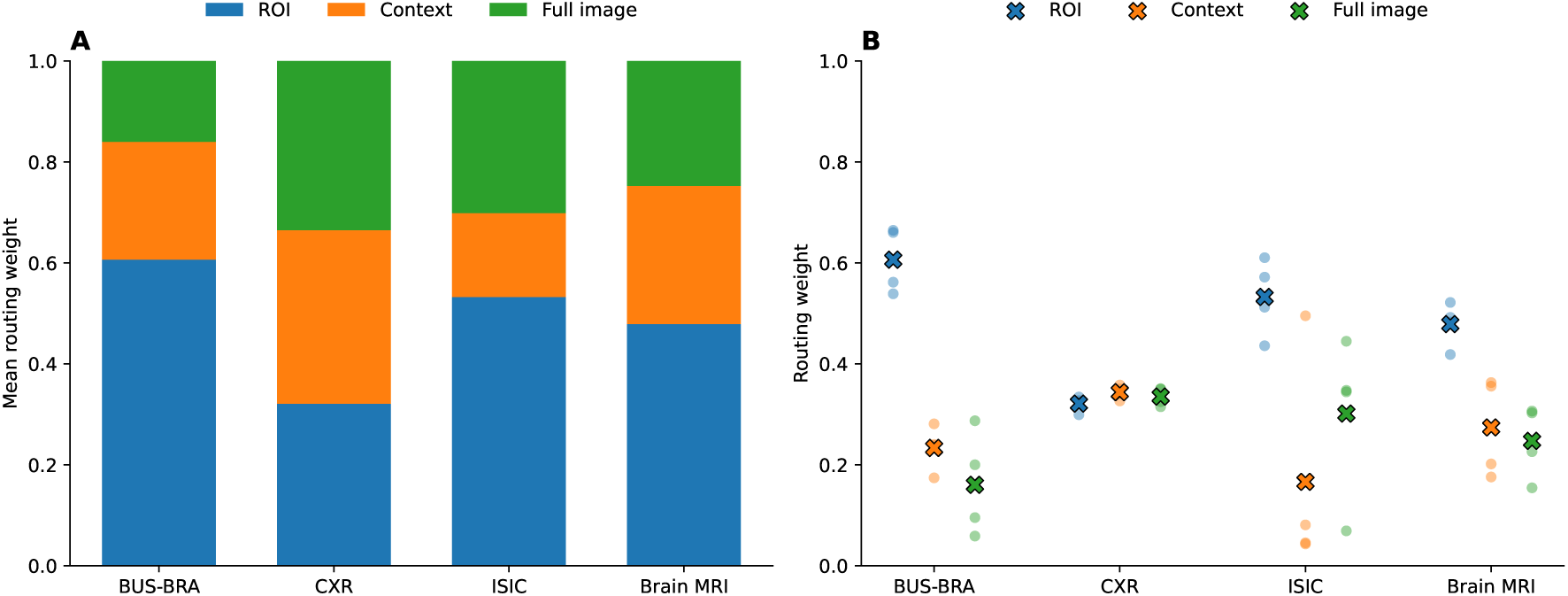
Adaptive spatial routing across datasets. (A) Mean routing composition across ROI, context, and full-image experts. (B) Routing weights from each of the four independent training seeds; larger X markers indicate the across-seed mean. The same routing component is shown with a consistent color in both panels

**Table 3.**
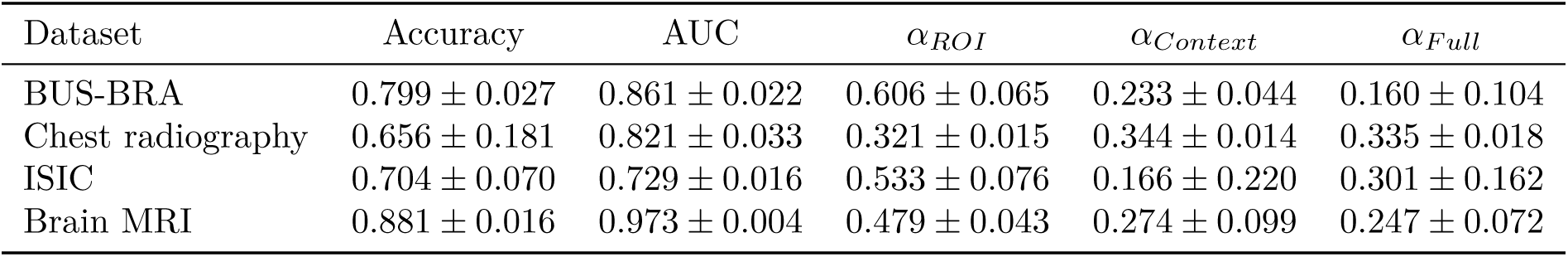
Experiment 3: ASR-MoE performance and learned routing. Accuracy, AUC, and routing weights are reported as mean ± SD across four independent training seeds. AUC is the primary discrimination metric; brain MRI AUC is macro-averaged one-vs-rest AUC.

The learned routing patterns differed across the studied classification tasks, indicating that ROI, surrounding-context, and global views offer different degrees of predictive usefulness. These weights describe the model’s relative reliance on each view, not the fraction of diagnostic information contained in a region. BUS-BRA was the clearest ROI-driven task, with mean ROI weight 0.606 ± 0.065 and ROI selected as the dominant expert in 99.8% ± 0.4% of cases across seeds. Chest radiography showed a different pattern: mean routing was nearly balanced across ROI (0.321 ± 0.015), context (0.344 ± 0.014), and full image (0.335 ± 0.018). ISIC was ROI-preferential on average (*α_ROI_* = 0.533 ± 0.076), but its exact routing mixture was less stable across training seeds, particularly for context (0.166 ± 0.220) and full-image routing (0.301 ± 0.162). This variability suggests that the broad preference for lesion-focused information was more reproducible than the precise allocation of the remaining routing mass (Online Resource 1, Table S5). Brain MRI showed a mixed strategy: ROI received the largest individual mean weight (0.479 ± 0.043), but context and full-image information together accounted for more than half of the mean routing mass. ROI was dominant in 71.6% ± 4.0% of MRI cases, with context and full-image experts dominating meaningful minorities of cases (Online Resource 1, Table S6).

#### 3.3.2 Routing Distributions

Averaging the routing weights for each test image across the four training seeds enabled case-level visualization without treating repeated model runs as independent observations. The resulting three-dimensional routing distributions showed distinct modality-specific geometries: BUS-BRA cases concentrated toward ROI-dominant routing, chest radiographs occupied a much more balanced region of the routing space, ISIC remained generally ROI-oriented but more dispersed, and brain MRI showed broad mixed routing across ROI, context, and full-image information. These distributions (Fig. 8) demonstrate that the cohort-level means in Table 3 did not arise from a single universal mixture applied to every case.

**Fig. 8.**
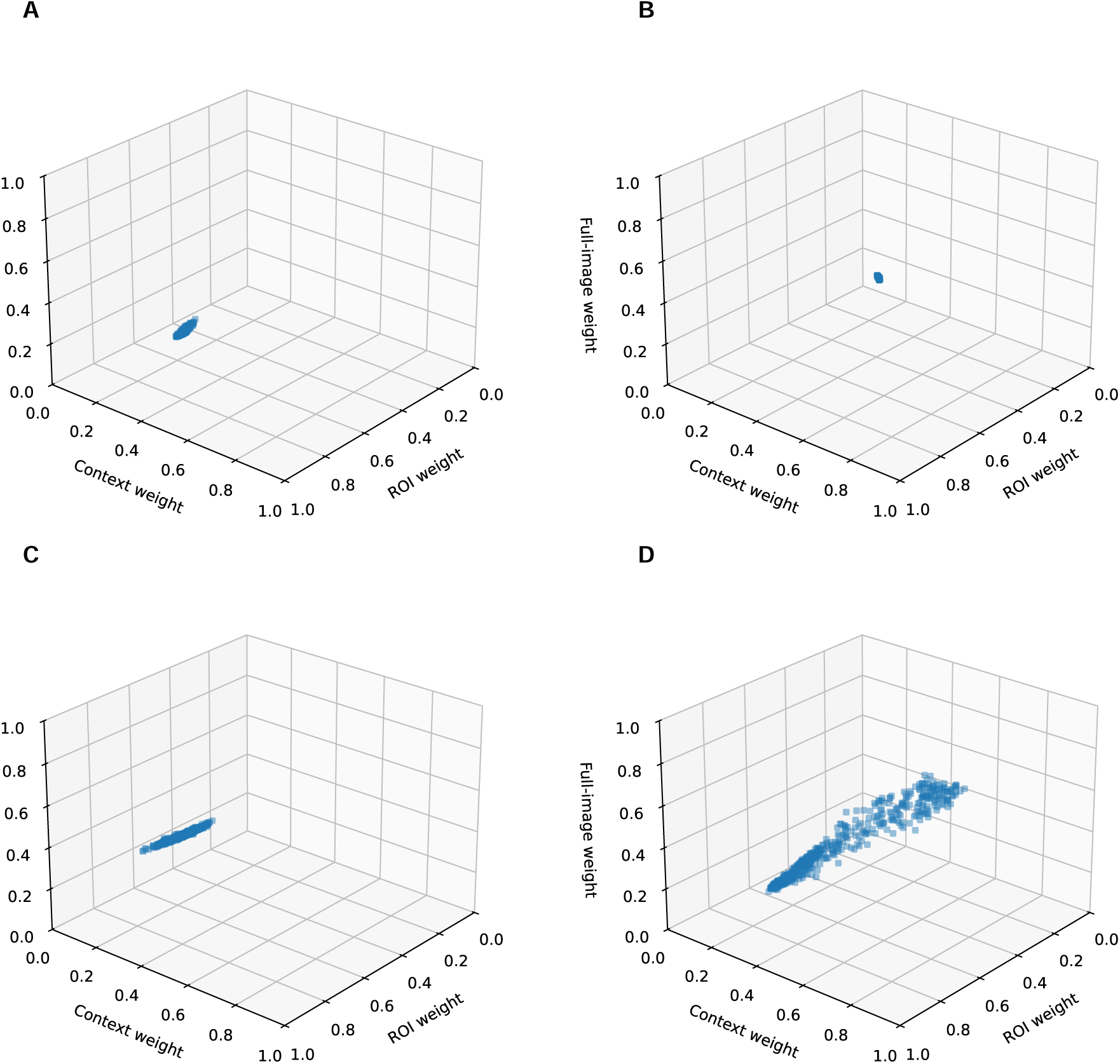
Case-level spatial routing across imaging tasks. Each point represents the ROI, context, and full-image routing weights of an individual held-out test case for (A) BUS-BRA, (B) chest radiography, (C) ISIC, and (D) brain MRI.

#### 3.3.3 Association Between Lesion Morphology and Routing

Morphology–routing associations differed by classification task rather than following one universal pattern. The analysis examined lesion extent and normalized perimeter as defined in Methods; the complete correlation matrix, including nonsignificant associations, is provided in Online Resource 1, Table S7.

Lesion extent showed clear modality-dependent associations with routing. In chest radiography, larger lesion extent was associated with greater ROI (*ρ* = 0.379, *q <* 0.001) and context routing (*ρ* = 0.287, *q* = 0.003) and lower full-image routing (*ρ* = −0.311, *q* = 0.001). ISIC showed a shift toward ROI routing with increasing lesion extent (*ρ* = 0.339, *q <* 0.001), accompanied by lower context (*ρ* = −0.349, *q <* 0.001) and full-image routing (*ρ* = −0.314, *q <* 0.001). The strongest associations were observed in brain MRI, where greater lesion extent was associated with increased ROI routing (*ρ* = 0.457, *q <* 0.001) and decreased context (*ρ* = −0.436, *q <* 0.001) and full-image routing (*ρ* = −0.465, *q <* 0.001). In BUS-BRA, lesion extent was not associated with ROI or full-image routing after FDR correction, but was positively associated with context routing (*ρ* = 0.295, *q <* 0.001).

Normalized perimeter showed a more modality-specific pattern. In chest radiography, greater normalized perimeter was associated with increased ROI (*ρ* = 0.386, *q <* 0.001) and context routing (*ρ* = 0.305, *q* = 0.002) and reduced full-image routing (*ρ* = −0.345, *q <* 0.001). Brain MRI showed a similar pattern, with increased ROI routing (*ρ* = 0.234, *q <* 0.001) and reduced context (*ρ* = −0.206, *q <* 0.001) and full-image routing (*ρ* = −0.252, *q <* 0.001). Normalized perimeter was not significantly associated with routing in ISIC after FDR correction. In BUS-BRA, normalized perimeter showed weaker positive association with context routing (*ρ* = 0.131, *q* = 0.015) and negative association with full-image routing (*ρ* = −0.141, *q* = 0.009), while ROI routing was not significantly associated. The task-specific patterns are visualized in Fig. 9; Online Resource 1, Table S7 provides the corresponding corrected significance values.

**Fig. 9.**
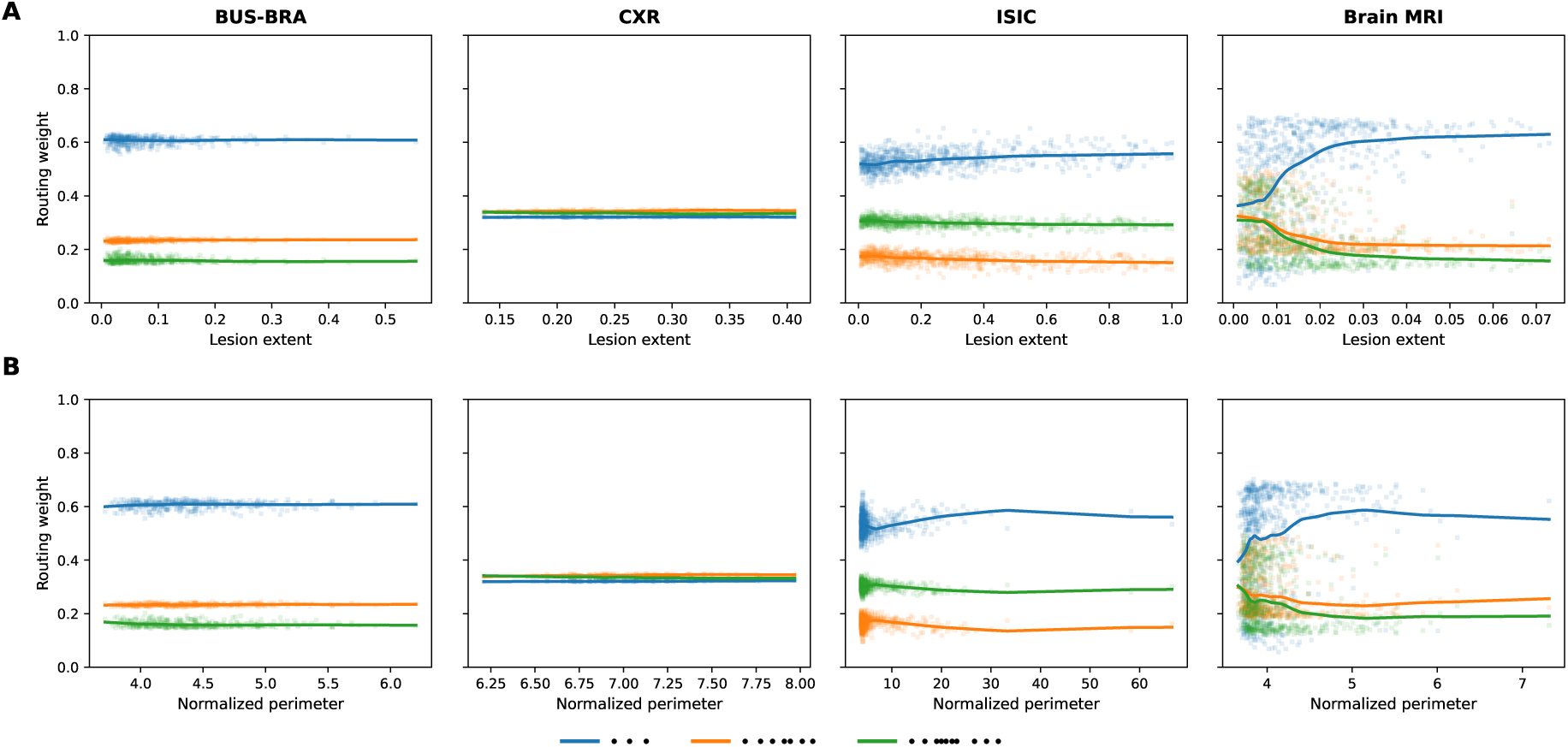
Association between lesion morphology and expert routing weights. (A) Lesion extent, defined as mask area divid<u>ed</u> by image area, versus ROI, context, and full-image routing weights. (B) Normalized perimeter (*P/*√*A*) versus the same routing weights. Points represent held-out test images and smooth curves visualize the observed trends. Statistical interpretation is based on modality-specific Spearman correlations with false-discovery-rate correction trained ASR-MoE views contribute within the adaptive architecture.

#### 3.3.4 Predictive Performance and Computational Comparison

The fixed-view ViT-Small classifiers in Experiment 1 provide predictive-performance references for the four datasets (AUC and accuracy in Online Resource 1, Table S1), while the profiling results below characterize computational costs. Its mean AUCs were 0.915 (BUS-BRA), 0.869 (chest radiography), 0.813 (ISIC), and 0.995 (brain MRI), compared descriptively with 0.861, 0.821, 0.729, and 0.973 for ASR-MoE, respectively. The fixed-view ViT-Small and ASR-MoE use different architectures and training procedures; this comparison describes the observed performance of the evaluated systems rather than isolating the causal effect of adaptive routing. The additional internal-expert analysis below addresses how the jointly

##### Internal expert comparison

The final ASR-MoE achieved a higher mean AUC than each of its jointly trained internal experts across all four classification tasks (Table 4). These expert heads are components jointly optimized within the MoE and should not be interpreted as independently trained baseline models. The comparison therefore characterizes the predictive performance of the adaptive combination relative to its individual spatial views, rather than establishing superiority over independently trained classifiers.

**Table 4.** ASR-MoE and internal expert performance. AUC values are reported as mean ± SD across four independent training runs.

| Dataset | ASR-MoE | ROI expert | Context expert | Full expert |
|---|---|---|---|---|
| BUS-BRA | **0.861 ± 0.022** | 0.851 ± 0.023 | 0.729 ± 0.047 | 0.734 ± 0.014 |
| Chest radiography | **0.821 ± 0.033** | 0.775 ± 0.018 | 0.817 ± 0.046 | 0.795 ± 0.045 |
| ISIC | **0.729 ± 0.016** | 0.719 ± 0.011 | 0.601 ± 0.012 | 0.635 ± 0.021 |
| Brain MRI | **0.973 ± 0.004** | 0.911 ± 0.020 | 0.860 ± 0.018 | 0.864 ± 0.012 |

##### Computational resource comparison

Computational profiling was conducted across 48 runs, comprising four datasets, four training seeds, and three model configurations: the full-image baseline, soft-mask baseline, and ASR-MoE. The proposed ASR-MoE contained 16.90 million total parameters, compared with 21.67 million for each baseline configuration, representing approximately 22% fewer parameters.

Across the evaluated datasets, ASR-MoE exhibited lower GPU memory requirements and hardware utilization but higher computational latency. Peak PyTorch GPU allocation was approximately 406 MB for ASR-MoE compared with 1,201 MB for the baseline configurations. ASR-MoE also demonstrated lower mean observed GPU VRAM usage, GPU utilization, and GPU power draw relative to the full-image baseline across all four datasets. However, these reductions were accompanied by longer training durations, higher inference latency, and lower inference throughput.

Together, these findings demonstrate a trade-off between model complexity, observed hardware resource usage, and execution speed. Although ASR-MoE exhibited a smaller parameter count and lower measured GPU resource usage, these advantages did not translate into faster training or inference. Lower GPU utilization and power draw should not independently be interpreted as evidence of greater computational or energy efficiency. Furthermore, training durations reflect differences in early-stopping epochs, and profiling conditions may contribute to the observed resource differences.

Table 5 summarizes model parameters, training duration, inference latency, and peak PyTorch GPU allocation. Fig. 10 illustrates GPU utilization, observed VRAM usage, GPU power draw, and inference throughput across the three model configurations.

**Fig. 10.**
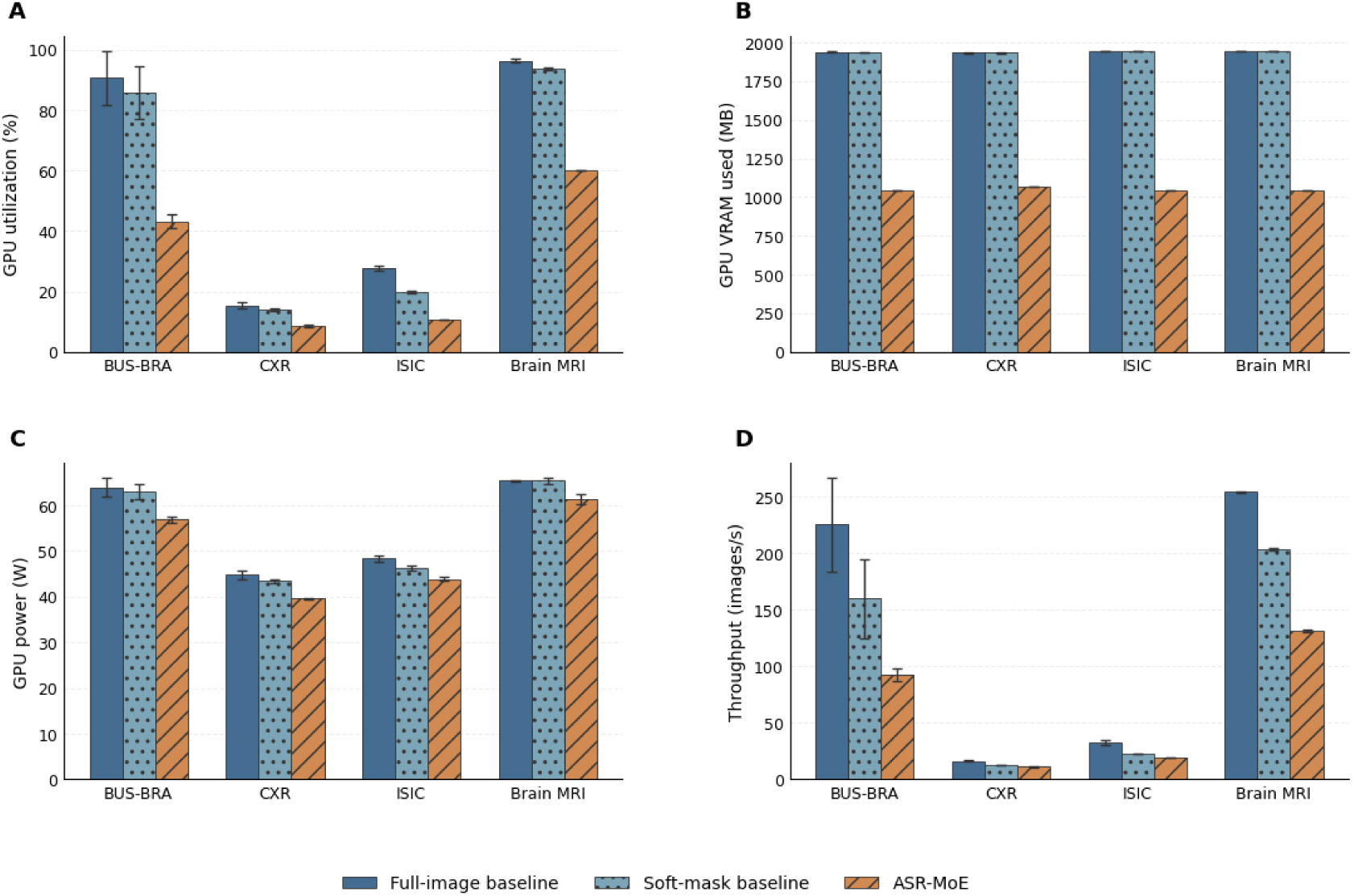
Computational resource profiling across four medical imaging datasets. (A) Mean GPU utilization (%), (B) mean observed GPU VRAM usage (MB), (C) mean GPU power draw (W), and (D) inference throughput (images/s). The full-image baseline, soft-mask baseline, and ASR-MoE are compared across four independent training seeds per dataset and configuration. Bars represent mean values, with error bars indicating standard deviations. GPU utilization, VRAM usage, and power summarize monitored hardware activity during the profiled runs, whereas throughput reflects inference performance. Lower GPU utilization or power draw does not necessarily imply greater computational or energy efficiency

**Table 5.** Computational profiling across four seeds. Training duration and inference latency are reported as mean ± SD. Parameters represent total model parameters in millions, and GPU memory represents mean peak PyTorch allocated memory (MB), rounded to the nearest MB.

| Dataset | Model | Parameters (M) | Training (min) | Inference (ms/image) | Peak GPU (MB) |
|---|---|---|---|---|---|
| BUS-BRA | Full-image baseline | 21.67 | 2.24 ± 0.38 | 5.79 ± 3.44 | 1201 |
|  | Soft-mask baseline | 21.67 | 1.51 ± 0.33 | 7.30 ± 3.10 | 1201 |
|  | ASR-MoE | 16.90 | 3.12 ± 0.20 | 11.10 ± 1.24 | 406 |
| Chest radiography | Full-image baseline | 21.67 | 2.81 ± 0.53 | 61.16 ± 2.95 | 1201 |
|  | Soft-mask baseline | 21.67 | 3.94 ± 1.10 | 78.54 ± 2.15 | 1201 |
|  | ASR-MoE | 16.90 | 8.79 ± 3.61 | 91.21 ± 5.75 | 406 |
| ISIC | Full-image baseline | 21.67 | 10.36 ± 2.02 | 30.87 ± 2.36 | 1201 |
|  | Soft-mask baseline | 21.67 | 12.42 ± 1.31 | 43.98 ± 0.64 | 1201 |
|  | ASR-MoE | 16.90 | 33.74 ± 2.15 | 51.64 ± 0.54 | 407 |
| Brain MRI | Full-image baseline | 21.67 | 3.09 ± 0.49 | 3.93 ± 0.01 | 1201 |
|  | Soft-mask baseline | 21.67 | 2.92 ± 0.60 | 4.91 ± 0.04 | 1201 |
|  | ASR-MoE | 16.90 | 4.11 ± 0.44 | 7.62 ± 0.04 | 406 |

## 4 Discussion

### 4.1 Implications

Our experiments identify spatial representation as a consequential design choice in segmentation-guided medical image classification. Lesion-focused views preserved substantial discriminative information in several tasks, while retaining surrounding tissue through padding or soft masking could recover additional signal. This interpretation is supported by Cheng et al., who investigated tumor-region augmentation for brain MRI classification [16], by the segmentation-and-classification experiments of Mahbod et al. in dermoscopy [8], and by studies integrating intratumoral and peritumoral information in breast ultrasound [9, 12]. Together, these comparisons support evaluating lesion and contextual information as complementary sources of diagnostic evidence rather than treating segmentation as a purely geometric preprocessing step. The segmentation-perturbation experiment extends this view by demonstrating that downstream discrimination depends on the structure of the retained image information as well as the overlap between predicted and reference masks. Our results show that boundary-preserving and lesion-center-disrupting perturbations can have markedly different classification consequences, even when their Dice scores suggest a different ranking of mask quality. This finding complements Mahbod et al.’s direct investigation of how segmentation-derived crops and background removal affect dermoscopic classification [8] and research examining the downstream consequences of segmentation errors in multiplexed tissue imaging [17]. This motivates assessing segmentation pipelines with task-level predictive endpoints alongside geometric overlap, particularly when masks determine which pixels remain available to a classifier.

ASR-MoE extends these findings from selecting a fixed representation to learning how much predictive usefulness to assign to ROI, lesion-removed context, and full-image views for individual cases. The learned mixtures show a strong lesion-centered preference in some tasks and a more balanced contribution from the three representations in others, with meaningful variation among cases within the same task. This builds on established mixture-of-experts models, in which learned gates combine specialized predictors [19, 20, 34], and is conceptually related to adaptive feature fusion in medical imaging [9]. ASR-MoE makes the spatial basis of this combination directly inspectable through its defined views and case-specific routing weights. The internal expert comparisons and across-seed analyses further characterize the predictive value and reproducibility of these learned combinations.

The observed relationships between lesion morphology and routing provide another level of interpretation. Lesion extent and normalized boundary complexity were associated with the relative usefulness assigned to different spatial views in task-dependent patterns. Size, shape, and margin characteristics are established components of lesion assessment, including structured breast-imaging and dermoscopic evaluation [35, 36]. Our findings connect these clinically recognizable spatial properties to the behavior of an adaptive representation model: the information emphasized by a classifier may vary with measurable characteristics of the lesion. The associations support a case-level account of spatial reliance and provide testable hypotheses for future evaluation across additional tasks.

The predictive and computational comparisons highlight the advantages of ASR-MoE as a compact, interpretable framework for adaptive spatial representation learning. By integrating three complementary views through compact DeiT-Tiny encoders, ASR-MoE enables case-specific weighting of lesion-centered, surrounding-context, and full-image information while maintaining a smaller overall parameter footprint [28]. Compared with the baseline configurations, ASR-MoE contained approximately 22% fewer total parameters and exhibited substantially lower recorded peak PyTorch GPU allocation. Hardware profiling further demonstrated consistently lower observed GPU VRAM consumption, GPU utilization, and mean GPU power draw relative to the full-image baseline across all four datasets. Notably, these reductions were achieved while processing three distinct spatial representations and providing case-level insight into their relative predictive usefulness. Together, these findings demonstrate that ASR-MoE combines adaptive multi-view learning and interpretable routing with a comparatively compact model architecture and a lower observed GPU resource footprint under the evaluated configurations.

### 4.2 Strengths and Limitations

One of the main strengths of this study is the connected evaluation of fixed spatial representations, controlled segmentation perturbations, and learned case-specific spatial routing across four distinct classification tasks. ASR-MoE separates three interpretable views and makes their relative predictive usefulness available for case-level analysis; seed-wise and morphology analyses provide complementary evidence about learned routing behavior. However, this study has limitations that should be noted. In our experiments, each modality included in the datasets is paired with a particular classification task, so independent modality and task effects cannot be disentangled. Finally, as ASR-MoE and the ViT-Small baselines use different backbones, their comparison describes the two systems as evaluated rather than isolating the effect of the routing mechanism. These limitations should be considered when extending the present computational findings to clinical settings.

### 4.3 Future Research

Future work should validate the spatial-representation findings and routing patterns on additional datasets, acquisition sites, and patient populations. Evaluating routing under domain shift and segmentation uncertainty, including alternative inpainting and ROI-construction strategies, would clarify the stability of the learned spatial mixtures. Architecture- and training-matched single-view comparisons could further isolate the value of adaptive routing, while prospective clinical studies could investigate whether case-level spatial preferences aid model review and error analysis.

## 5 Conclusions

This study systematically investigated how spatial representation influences medical image classification across four distinct imaging tasks, examining not only the diagnostic information retained within lesion-centered regions but also the contribution of surrounding tissue, the effects of segmentation uncertainty, and the potential for adaptive integration of complementary spatial information. Through three connected experiments, we demonstrated that spatial representation is an important component of segmentation-guided classification and that its predictive usefulness varies across imaging tasks and individual cases.

In the first experiment, we compared full-image classification with soft masking, hard masking, tight lesion cropping, and lesion cropping with an additional 25% margin. Our findings showed that lesion-centered representations can retain substantial diagnostic information, particularly when surrounding anatomical context is preserved. However, the relative performance of these representations differed across datasets, highlighting that neither strict lesion isolation nor full-image analysis provides a universally optimal spatial strategy. The second experiment extended this investigation by evaluating the downstream effects of controlled segmentation-mask perturbations. We found that classification robustness depended on the spatial structure of segmentation errors and the masking strategy employed. Importantly, geometric overlap between segmentation masks did not consistently reflect their downstream predictive utility, demonstrating the value of evaluating segmentation quality in relation to the classification task rather than relying exclusively on conventional overlap metrics.

Building on these observations, we introduced the ASR-MoE, a representation-aware classification framework that integrates lesion-centered, lesion-removed contextual, and full-image information through learned, case-specific routing. The resulting routing distributions revealed distinct preferences across imaging tasks and individual images, providing insight into the relative predictive usefulness of different spatial representations. Furthermore, associations between lesion morphology and routing preferences demonstrated that measurable spatial characteristics can help characterize how the model combines these complementary views. By using compact expert encoders, ASR-MoE also demonstrated a parameter-efficient architecture, while computational profiling identified the additional runtime costs associated with multi-view processing.

Collectively, these findings establish a more comprehensive perspective on segmentation-guided medical image classification, connecting spatial information retention, segmentation robustness, and adaptive representation learning within a unified experimental framework. The principal contribution of this work is not limited to the development of another classification architecture, but extends to understanding how lesion-specific, contextual, and global information contribute to predictive performance. ASR-MoE provides a foundation for investigating these relationships at the individual-case level and supports further development of spatially adaptive, interpretable classification approaches across medical imaging applications.

## Statements and Declarations

### Data Availability Statement

All four datasets analyzed in this study are publicly available: the BUS-BRA breast ultrasound dataset (https://doi.org/10.5281/zenodo.8231412), the NLM tuberculosis chest X-ray dataset (https://doi.org/10.3978/j.issn.2223-4292.2014.11.20), the ISIC 2018 skin lesion dataset (https://doi.org/10.48550/arXiv.1902.03368), and the Figshare brain tumor MRI dataset (https://doi.org/10.6084/m9.figshare.1512427).

### Code Availability

The source code for dataset preparation, spatial representation experiments, segmentation-mask perturbation experiments, adaptive spatial routing, and computational profiling is publicly available at https://github.com/SarthakChelsea/Beyond-the-Lesion-Adaptive-Spatial-Routing.

### Ethics Approval

This study involved secondary analysis of publicly available, de-identified medical imaging datasets, including breast ultrasound, chest radiography, dermoscopy, and brain magnetic resonance imaging. No new patient data were collected, and the study did not involve direct participant recruitment, interaction, or intervention. All analyses were conducted using previously released datasets for computational research. Ethical approvals and consent procedures associated with the original data collection remain the responsibility of the respective source studies. No additional institutional ethics approval is claimed for the present analysis.

### Consent to Participate

Not applicable. This study utilized publicly available, de-identified datasets and did not involve direct participant recruitment or interaction.

### Consent to Publish

Not applicable. This study utilized publicly available, de-identified datasets and does not contain any personally identifiable participant information.

### Funding

The authors received no specific financial support for the research, authorship, and publication of this article.

### Competing Interests

The authors declare that the research was conducted in the absence of any commercial or financial relationships that could be construed as a potential conflict of interest.

### Author Contributions

Sarthak Mahapatra contributed to study methodology, software development, implementation of the experiments, formal analysis, visualization, and drafting of the manuscript. Mihir Gupta contributed clinical guidance, assessment of medical relevance, and interpretation of the findings. Mauro Nievas Offidani contributed methodological and scientific guidance, interpretation of results, and manuscript review and revision. All authors reviewed and approved the manuscript.

## Supplementary Information

Online Resource 1 (ESM PDF): Supplementary Tables S1–S7 report fixed-representation metrics, segmentation perturbation results, Dice–AUC correlations, dominant expert fractions, routing stability, morphology–routing correlations, and paired ROI +25% significance tests.

## Notes

### Competing Interest Statement

The authors have declared no competing interest.

### Clinical Protocols

https://github.com/SarthakChelsea/Beyond-the-Lesion-Adaptive-Spatial-Routing.

### Author Declarations

The study exclusively used publicly available, de-identified human medical imaging data from the following four sources: 1. BUS-BRA breast ultrasound dataset: https://doi.org/10.5281/zenodo.8231412 2. National Library of Medicine (NLM) tuberculosis chest radiography datasets: https://lhncbc.nlm.nih.gov/CHRB/CHRB-resources.html 3. ISIC 2018 skin lesion dataset: https://challenge.isic-archive.com/data/ 4. Figshare brain tumor MRI dataset: https://doi.org/10.6084/m9.figshare.1512427 No new patient data were collected, and no direct participant recruitment, interaction, or intervention was conducted.

