## Supplementary Tables S1-S7 for "Beyond the Lesion: Adaptive Spatial Routing Reveals Modality- and Task-Dependent Representation Strategies in Medical Image Classification"

### Electronic Supplementary Material

Journal of Imaging Informatics in Medicine

[1]Department of Neurosurgery, Yale School of Medicine, New Haven, CT, USA
[2]Argenticare, Córdoba, Argentina
[*]Corresponding author: sarthak.mahapatra@yale.edu


**Supplementary Table S1:** Experiment 1 accuracy and AUC across five fixed representations.

| Dataset | Representation | Accuracy (mean ± SD) | AUC (mean ± SD) |
|---|---|---|---|
| BUS-BRA | Full image | $0.847 \pm 0.028$ | $0.915 \pm 0.018$ |
| | Soft mask | $0.724 \pm 0.054$ | $0.796 \pm 0.032$ |
| | Hard mask | $0.653 \pm 0.170$ | $0.808 \pm 0.080$ |
| | Lesion crop | $0.376 \pm 0.029$ | $0.707 \pm 0.054$ |
| | ROI +25% | $0.402 \pm 0.023$ | $0.740 \pm 0.057$ |
| Chest radiography | Full image | $0.817 \pm 0.028$ | $0.869 \pm 0.014$ |
| | Soft mask | $0.826 \pm 0.024$ | $0.862 \pm 0.014$ |
| | Hard mask | $0.538 \pm 0.106$ | $0.824 \pm 0.022$ |
| | Lesion crop | $0.491 \pm 0.010$ | $0.800 \pm 0.023$ |
| | ROI +25% | $0.685 \pm 0.076$ | $0.835 \pm 0.043$ |
| ISIC | Full image | $0.755 \pm 0.073$ | $0.813 \pm 0.005$ |
| | Soft mask | $0.680 \pm 0.105$ | $0.786 \pm 0.013$ |
| | Hard mask | $0.413 \pm 0.133$ | $0.718 \pm 0.037$ |
| | Lesion crop | $0.573 \pm 0.146$ | $0.763 \pm 0.017$ |
| | ROI +25% | $0.743 \pm 0.088$ | $0.781 \pm 0.018$ |
| Brain MRI | Full image | $0.958 \pm 0.013$ | $0.995 \pm 0.003$ |
| | Soft mask | $0.761 \pm 0.088$ | $0.962 \pm 0.020$ |
| | Hard mask | $0.394 \pm 0.096$ | $0.748 \pm 0.042$ |
| | Lesion crop | $0.438 \pm 0.080$ | $0.620 \pm 0.038$ |
| | ROI +25% | $0.467 \pm 0.065$ | $0.683 \pm 0.052$ |

**Supplementary Table S2:** Paired significance tests for ROI +25% using duplicate-safe ensemble predictions.

| Dataset | Comparator | Comparator AUC | ROI +25% AUC | $\Delta$AUC | $p$ | $q$ | Test |
|---|---|---|---|---|---|---|---|
| BUS-BRA | Full image | 0.943515 | 0.772109 | $-0.171406$ | $< 0.001$ | $< 0.001$ | DeLong |
| BUS-BRA | Tight crop | 0.728021 | 0.772109 | $+0.044088$ | 0.0431 | 0.0690 | DeLong |
| CXR | Full image | 0.875798 | 0.849617 | $-0.026181$ | 0.3149 | 0.3599 | DeLong |
| CXR | Tight crop | 0.832695 | 0.849617 | $+0.016922$ | 0.6510 | 0.6510 | DeLong |
| ISIC | Full image | 0.840050 | 0.822819 | $-0.017232$ | 0.2175 | 0.2900 | DeLong |
| ISIC | Tight crop | 0.789411 | 0.822819 | $+0.033408$ | 0.0304 | 0.0608 | DeLong |
| Brain MRI | Full image | 0.995347 | 0.693589 | $-0.301757$ | $< 0.001$ | $< 0.001$ | Permutation |
| Brain MRI | Tight crop | 0.607036 | 0.693589 | $+0.086554$ | $< 0.001$ | $< 0.001$ | Permutation |

$\Delta$AUC = ROI +25% minus comparator; $p$ = unadjusted $p$-value; $q$ = FDR-adjusted $p$-value.

**Supplementary Table S3:** Experiment 2 perturbation results. Dice, accuracy, and AUC are mean ± SD across four training seeds; `none` denotes clean masks.

| Dataset | Masking | Perturbation | Dice | Accuracy | AUC |
|---|---|---|---|---|---|
| BUS-BRA | Hard | blobs_heavy | 0.507 ± 0.001 | 0.659 ± 0.218 | 0.835 ± 0.029 |
| BUS-BRA | Hard | boundary_only | 0.081 ± 0.000 | 0.841 ± 0.024 | 0.933 ± 0.012 |
| BUS-BRA | Hard | center_blob | 0.280 ± 0.000 | 0.677 ± 0.006 | 0.638 ± 0.065 |
| BUS-BRA | Hard | dilate | 0.902 ± 0.000 | 0.779 ± 0.159 | 0.941 ± 0.012 |
| BUS-BRA | Hard | dilate_strong | 0.550 ± 0.000 | 0.841 ± 0.033 | 0.907 ± 0.031 |
| BUS-BRA | Hard | erode | 0.884 ± 0.000 | 0.820 ± 0.091 | 0.929 ± 0.020 |
| BUS-BRA | Hard | erode_strong | 0.190 ± 0.000 | 0.755 ± 0.021 | 0.731 ± 0.058 |
| BUS-BRA | Hard | holes_heavy | 0.841 ± 0.010 | 0.649 ± 0.182 | 0.856 ± 0.052 |
| BUS-BRA | Hard | invert | 0.000 ± 0.000 | 0.801 ± 0.013 | 0.947 ± 0.009 |
| BUS-BRA | Hard | none | 1.000 ± 0.000 | 0.783 ± 0.144 | 0.938 ± 0.013 |
| BUS-BRA | Hard | random_mask | 0.115 ± 0.000 | 0.613 ± 0.129 | 0.569 ± 0.074 |
| BUS-BRA | Hard | shift_large | 0.283 ± 0.015 | 0.799 ± 0.120 | 0.932 ± 0.009 |
| BUS-BRA | Hard | shift_small | 0.628 ± 0.000 | 0.793 ± 0.175 | 0.941 ± 0.019 |
| BUS-BRA | Soft | blobs_heavy | 0.507 ± 0.001 | 0.785 ± 0.022 | 0.823 ± 0.046 |
| BUS-BRA | Soft | boundary_only | 0.081 ± 0.000 | 0.813 ± 0.031 | 0.936 ± 0.011 |
| BUS-BRA | Soft | center_blob | 0.280 ± 0.000 | 0.689 ± 0.009 | 0.652 ± 0.070 |
| BUS-BRA | Soft | dilate | 0.902 ± 0.000 | 0.873 ± 0.030 | 0.945 ± 0.006 |
| BUS-BRA | Soft | dilate_strong | 0.550 ± 0.000 | 0.837 ± 0.032 | 0.917 ± 0.016 |
| BUS-BRA | Soft | erode | 0.884 ± 0.000 | 0.785 ± 0.020 | 0.931 ± 0.011 |
| BUS-BRA | Soft | erode_strong | 0.190 ± 0.000 | 0.719 ± 0.013 | 0.845 ± 0.048 |
| BUS-BRA | Soft | holes_heavy | 0.841 ± 0.010 | 0.811 ± 0.018 | 0.899 ± 0.019 |
| BUS-BRA | Soft | invert | 0.000 ± 0.000 | 0.803 ± 0.024 | 0.929 ± 0.011 |
| BUS-BRA | Soft | none | 1.000 ± 0.000 | 0.833 ± 0.023 | 0.937 ± 0.005 |
| BUS-BRA | Soft | random_mask | 0.115 ± 0.000 | 0.693 ± 0.012 | 0.754 ± 0.037 |
| BUS-BRA | Soft | shift_large | 0.283 ± 0.015 | 0.819 ± 0.017 | 0.903 ± 0.015 |
| BUS-BRA | Soft | shift_small | 0.628 ± 0.000 | 0.845 ± 0.020 | 0.942 ± 0.006 |
| CXR | Hard | blobs_heavy | 0.841 ± 0.001 | 0.643 ± 0.089 | 0.773 ± 0.043 |
| CXR | Hard | boundary_only | 0.059 ± 0.000 | 0.518 ± 0.060 | 0.635 ± 0.009 |
| CXR | Hard | center_blob | 0.458 ± 0.000 | 0.587 ± 0.067 | 0.705 ± 0.075 |
| CXR | Hard | dilate | 0.931 ± 0.000 | 0.654 ± 0.087 | 0.805 ± 0.036 |
| CXR | Hard | dilate_strong | 0.649 ± 0.000 | 0.632 ± 0.045 | 0.757 ± 0.083 |
| CXR | Hard | erode | 0.924 ± 0.000 | 0.632 ± 0.078 | 0.810 ± 0.041 |
| CXR | Hard | erode_strong | 0.361 ± 0.000 | 0.542 ± 0.097 | 0.749 ± 0.032 |
| CXR | Hard | holes_heavy | 0.860 ± 0.005 | 0.578 ± 0.064 | 0.796 ± 0.027 |
| CXR | Hard | invert | 0.000 ± 0.000 | 0.636 ± 0.154 | 0.830 ± 0.025 |
| CXR | Hard | none | 1.000 ± 0.000 | 0.658 ± 0.077 | 0.798 ± 0.046 |
| CXR | Hard | random_mask | 0.272 ± 0.000 | 0.482 ± 0.000 | 0.531 ± 0.078 |
| CXR | Hard | shift_large | 0.427 ± 0.021 | 0.583 ± 0.060 | 0.710 ± 0.038 |
| CXR | Hard | shift_small | 0.741 ± 0.000 | 0.618 ± 0.100 | 0.771 ± 0.057 |
| CXR | Soft | blobs_heavy | 0.841 ± 0.001 | 0.788 ± 0.047 | 0.864 ± 0.023 |
| CXR | Soft | boundary_only | 0.059 ± 0.000 | 0.799 ± 0.063 | 0.896 ± 0.009 |
| CXR | Soft | center_blob | 0.458 ± 0.000 | 0.786 ± 0.079 | 0.839 ± 0.011 |
| CXR | Soft | dilate | 0.931 ± 0.000 | 0.835 ± 0.015 | 0.885 ± 0.020 |
| CXR | Soft | dilate_strong | 0.649 ± 0.000 | 0.761 ± 0.069 | 0.841 ± 0.050 |
| CXR | Soft | erode | 0.924 ± 0.000 | 0.828 ± 0.009 | 0.880 ± 0.020 |
| CXR | Soft | erode_strong | 0.361 ± 0.000 | 0.812 ± 0.037 | 0.856 ± 0.038 |
| CXR | Soft | holes_heavy | 0.860 ± 0.005 | 0.819 ± 0.030 | 0.883 ± 0.027 |

| Dataset | Masking | Perturbation | Dice | Accuracy | AUC |
|---|---|---|---|---|---|
| CXR | Soft | invert | $0.000 \pm 0.000$ | $0.647 \pm 0.097$ | $0.855 \pm 0.017$ |
| CXR | Soft | none | $1.000 \pm 0.000$ | $0.842 \pm 0.018$ | $0.881 \pm 0.021$ |
| CXR | Soft | random_mask | $0.272 \pm 0.000$ | $0.585 \pm 0.135$ | $0.799 \pm 0.048$ |
| CXR | Soft | shift_large | $0.427 \pm 0.021$ | $0.792 \pm 0.036$ | $0.845 \pm 0.044$ |
| CXR | Soft | shift_small | $0.741 \pm 0.000$ | $0.821 \pm 0.019$ | $0.880 \pm 0.022$ |
| ISIC | Hard | blobs_heavy | $0.702 \pm 0.000$ | $0.798 \pm 0.043$ | $0.748 \pm 0.023$ |
| ISIC | Hard | boundary_only | $0.053 \pm 0.000$ | $0.745 \pm 0.084$ | $0.657 \pm 0.016$ |
| ISIC | Hard | center_blob | $0.553 \pm 0.000$ | $0.800 \pm 0.017$ | $0.701 \pm 0.026$ |
| ISIC | Hard | dilate | $0.933 \pm 0.000$ | $0.793 \pm 0.041$ | $0.766 \pm 0.017$ |
| ISIC | Hard | dilate_strong | $0.680 \pm 0.000$ | $0.802 \pm 0.023$ | $0.763 \pm 0.008$ |
| ISIC | Hard | erode | $0.923 \pm 0.000$ | $0.762 \pm 0.070$ | $0.750 \pm 0.032$ |
| ISIC | Hard | erode_strong | $0.469 \pm 0.000$ | $0.714 \pm 0.150$ | $0.706 \pm 0.061$ |
| ISIC | Hard | holes_heavy | $0.855 \pm 0.001$ | $0.686 \pm 0.104$ | $0.686 \pm 0.024$ |
| ISIC | Hard | invert | $0.000 \pm 0.000$ | $0.779 \pm 0.011$ | $0.691 \pm 0.024$ |
| ISIC | Hard | none | $1.000 \pm 0.000$ | $0.783 \pm 0.057$ | $0.761 \pm 0.029$ |
| ISIC | Hard | random_mask | $0.220 \pm 0.000$ | $0.796 \pm 0.003$ | $0.524 \pm 0.039$ |
| ISIC | Hard | shift_large | $0.490 \pm 0.008$ | $0.764 \pm 0.062$ | $0.740 \pm 0.035$ |
| ISIC | Hard | shift_small | $0.767 \pm 0.000$ | $0.771 \pm 0.060$ | $0.756 \pm 0.026$ |
| ISIC | Soft | blobs_heavy | $0.702 \pm 0.000$ | $0.827 \pm 0.011$ | $0.786 \pm 0.010$ |
| ISIC | Soft | boundary_only | $0.053 \pm 0.000$ | $0.816 \pm 0.009$ | $0.770 \pm 0.018$ |
| ISIC | Soft | center_blob | $0.553 \pm 0.000$ | $0.808 \pm 0.009$ | $0.741 \pm 0.035$ |
| ISIC | Soft | dilate | $0.933 \pm 0.000$ | $0.825 \pm 0.007$ | $0.795 \pm 0.010$ |
| ISIC | Soft | dilate_strong | $0.680 \pm 0.000$ | $0.822 \pm 0.016$ | $0.770 \pm 0.015$ |
| ISIC | Soft | erode | $0.923 \pm 0.000$ | $0.823 \pm 0.008$ | $0.802 \pm 0.004$ |
| ISIC | Soft | erode_strong | $0.469 \pm 0.000$ | $0.816 \pm 0.010$ | $0.775 \pm 0.004$ |
| ISIC | Soft | holes_heavy | $0.855 \pm 0.001$ | $0.809 \pm 0.011$ | $0.746 \pm 0.013$ |
| ISIC | Soft | invert | $0.000 \pm 0.000$ | $0.807 \pm 0.010$ | $0.745 \pm 0.020$ |
| ISIC | Soft | none | $1.000 \pm 0.000$ | $0.822 \pm 0.009$ | $0.799 \pm 0.010$ |
| ISIC | Soft | random_mask | $0.220 \pm 0.000$ | $0.804 \pm 0.006$ | $0.702 \pm 0.023$ |
| ISIC | Soft | shift_large | $0.490 \pm 0.008$ | $0.809 \pm 0.015$ | $0.779 \pm 0.006$ |
| ISIC | Soft | shift_small | $0.767 \pm 0.000$ | $0.822 \pm 0.005$ | $0.796 \pm 0.010$ |
| Brain MRI | Hard | blobs_heavy | $0.192 \pm 0.001$ | $0.470 \pm 0.078$ | $0.836 \pm 0.024$ |
| Brain MRI | Hard | boundary_only | $0.154 \pm 0.000$ | $0.473 \pm 0.017$ | $0.656 \pm 0.033$ |
| Brain MRI | Hard | center_blob | $0.116 \pm 0.000$ | $0.644 \pm 0.046$ | $0.899 \pm 0.040$ |
| Brain MRI | Hard | dilate | $0.814 \pm 0.000$ | $0.590 \pm 0.101$ | $0.861 \pm 0.044$ |
| Brain MRI | Hard | dilate_strong | $0.334 \pm 0.000$ | $0.618 \pm 0.014$ | $0.822 \pm 0.077$ |
| Brain MRI | Hard | erode | $0.744 \pm 0.000$ | $0.546 \pm 0.103$ | $0.835 \pm 0.039$ |
| Brain MRI | Hard | erode_strong | $0.008 \pm 0.000$ | $0.414 \pm 0.098$ | $0.535 \pm 0.015$ |
| Brain MRI | Hard | holes_heavy | $0.809 \pm 0.004$ | $0.546 \pm 0.088$ | $0.818 \pm 0.036$ |
| Brain MRI | Hard | invert | $0.000 \pm 0.000$ | $0.750 \pm 0.036$ | $0.915 \pm 0.015$ |
| Brain MRI | Hard | none | $1.000 \pm 0.000$ | $0.568 \pm 0.112$ | $0.875 \pm 0.038$ |
| Brain MRI | Hard | random_mask | $0.030 \pm 0.000$ | $0.487 \pm 0.023$ | $0.698 \pm 0.066$ |
| Brain MRI | Hard | shift_large | $0.086 \pm 0.007$ | $0.412 \pm 0.077$ | $0.607 \pm 0.043$ |
| Brain MRI | Hard | shift_small | $0.336 \pm 0.000$ | $0.489 \pm 0.084$ | $0.703 \pm 0.056$ |
| Brain MRI | Soft | blobs_heavy | $0.192 \pm 0.001$ | $0.807 \pm 0.056$ | $0.975 \pm 0.010$ |
| Brain MRI | Soft | boundary_only | $0.154 \pm 0.000$ | $0.780 \pm 0.032$ | $0.935 \pm 0.034$ |
| Brain MRI | Soft | center_blob | $0.116 \pm 0.000$ | $0.825 \pm 0.046$ | $0.964 \pm 0.011$ |
| Brain MRI | Soft | dilate | $0.814 \pm 0.000$ | $0.948 \pm 0.013$ | $0.994 \pm 0.004$ |
| Brain MRI | Soft | dilate_strong | $0.334 \pm 0.000$ | $0.875 \pm 0.052$ | $0.977 \pm 0.007$ |

| Dataset | Masking | Perturbation | Dice | Accuracy | AUC |
|---|---|---|---|---|---|
| Brain MRI | Soft | erode | $0.744 \pm 0.000$ | $0.932 \pm 0.013$ | $0.992 \pm 0.004$ |
| Brain MRI | Soft | erode_strong | $0.008 \pm 0.000$ | $0.775 \pm 0.043$ | $0.915 \pm 0.034$ |
| Brain MRI | Soft | holes_heavy | $0.809 \pm 0.004$ | $0.929 \pm 0.021$ | $0.988 \pm 0.005$ |
| Brain MRI | Soft | invert | $0.000 \pm 0.000$ | $0.731 \pm 0.048$ | $0.899 \pm 0.028$ |
| Brain MRI | Soft | none | $1.000 \pm 0.000$ | $0.955 \pm 0.014$ | $0.996 \pm 0.002$ |
| Brain MRI | Soft | random_mask | $0.030 \pm 0.000$ | $0.687 \pm 0.089$ | $0.854 \pm 0.019$ |
| Brain MRI | Soft | shift_large | $0.086 \pm 0.007$ | $0.759 \pm 0.050$ | $0.914 \pm 0.024$ |
| Brain MRI | Soft | shift_small | $0.336 \pm 0.000$ | $0.853 \pm 0.033$ | $0.970 \pm 0.008$ |

**Supplementary Table S4:** Dice similarity versus AUC degradation.

| Dataset | Masking strategy | Spearman $\rho$ | $p$-value |
|---|---|---|---|
| BUS-BRA | Soft | 0.371 | 0.236 |
| BUS-BRA | Hard | 0.126 | 0.697 |
| Chest radiography | Soft | 0.420 | 0.175 |
| Chest radiography | Hard | 0.497 | 0.101 |
| ISIC | Soft | 0.622 | 0.031 |
| ISIC | Hard | 0.678 | 0.015 |
| Brain MRI | Soft | 0.930 | $< 0.001$ |
| Brain MRI | Hard | 0.210 | 0.513 |

**Supplementary Table S5:** Routing stability across four training seeds.

| Dataset | Routing component | Mean | SD | Minimum | Maximum |
|---|---|---|---|---|---|
| BUS-BRA | ROI | 0.6063 | 0.0654 | 0.5387 | 0.6644 |
| BUS-BRA | Context | 0.2334 | 0.0442 | 0.1741 | 0.2811 |
| BUS-BRA | Full | 0.1603 | 0.1036 | 0.0588 | 0.2872 |
| Chest radiography | ROI | 0.3211 | 0.0153 | 0.2991 | 0.3342 |
| Chest radiography | Context | 0.3438 | 0.0136 | 0.3264 | 0.3580 |
| Chest radiography | Full | 0.3351 | 0.0180 | 0.3149 | 0.3509 |
| ISIC | ROI | 0.5325 | 0.0760 | 0.4358 | 0.6102 |
| ISIC | Context | 0.1662 | 0.2200 | 0.0432 | 0.4951 |
| ISIC | Full | 0.3014 | 0.1617 | 0.0691 | 0.4447 |
| Brain MRI | ROI | 0.4787 | 0.0435 | 0.4184 | 0.5215 |
| Brain MRI | Context | 0.2740 | 0.0991 | 0.1758 | 0.3629 |
| Brain MRI | Full | 0.2473 | 0.0723 | 0.1543 | 0.3064 |

**Supplementary Table S6:** Dominant expert fractions.

| Dataset | ROI dominant (%) | Context dominant (%) | Full dominant (%) |
|---|---|---|---|
| BUS-BRA | $99.8 \pm 0.4$ | $0.0 \pm 0.0$ | $0.2 \pm 0.4$ |
| Chest radiography | $0.0 \pm 0.0$ | $69.9 \pm 35.8$ | $30.1 \pm 35.8$ |
| ISIC | $79.3 \pm 33.5$ | $17.5 \pm 35.1$ | $3.2 \pm 6.4$ |
| Brain MRI | $71.6 \pm 4.0$ | $14.6 \pm 7.5$ | $13.8 \pm 9.1$ |

**Supplementary Table S7:** Lesion morphology and adaptive routing.

| Dataset | Geometry | Routing | $N$ | Spearman $\rho$ | $p$-value | FDR $q$ |
|---|---|---|---:|---:|---:|---:|
| BUS-BRA | Lesion extent | ROI | 375 | -0.066 | 0.200 | 0.221 |
| | Lesion extent | Context | 375 | 0.295 | $< 0.001$ | $< 0.001$ |
| | Lesion extent | Full | 375 | -0.042 | 0.421 | 0.421 |
| | Normalized perimeter | ROI | 375 | 0.066 | 0.202 | 0.221 |
| | Normalized perimeter | Context | 375 | 0.131 | 0.011 | 0.015 |
| | Normalized perimeter | Full | 375 | -0.141 | 0.006 | 0.009 |
| Chest radiography | Lesion extent | ROI | 112 | 0.379 | $< 0.001$ | $< 0.001$ |
| | Lesion extent | Context | 112 | 0.287 | 0.002 | 0.003 |
| | Lesion extent | Full | 112 | -0.311 | $< 0.001$ | 0.001 |
| | Normalized perimeter | ROI | 112 | 0.386 | $< 0.001$ | $< 0.001$ |
| | Normalized perimeter | Context | 112 | 0.305 | 0.001 | 0.002 |
| | Normalized perimeter | Full | 112 | -0.345 | $< 0.001$ | $< 0.001$ |
| ISIC | Lesion extent | ROI | 734 | 0.339 | $< 0.001$ | $< 0.001$ |
| | Lesion extent | Context | 734 | -0.349 | $< 0.001$ | $< 0.001$ |
| | Lesion extent | Full | 734 | -0.314 | $< 0.001$ | $< 0.001$ |
| | Normalized perimeter | ROI | 734 | 0.051 | 0.168 | 0.202 |
| | Normalized perimeter | Context | 734 | -0.045 | 0.227 | 0.237 |
| | Normalized perimeter | Full | 734 | -0.060 | 0.107 | 0.135 |
| Brain MRI | Lesion extent | ROI | 613 | 0.457 | $< 0.001$ | $< 0.001$ |
| | Lesion extent | Context | 613 | -0.436 | $< 0.001$ | $< 0.001$ |
| | Lesion extent | Full | 613 | -0.465 | $< 0.001$ | $< 0.001$ |
| | Normalized perimeter | ROI | 613 | 0.234 | $< 0.001$ | $< 0.001$ |
| | Normalized perimeter | Context | 613 | -0.206 | $< 0.001$ | $< 0.001$ |
| | Normalized perimeter | Full | 613 | -0.252 | $< 0.001$ | $< 0.001$ |
